# Shifting the focus of cardiovascular genetic counseling to where it matters most: Results of RESEQUENCE-GC, a randomized trial of pre vs posttest counseling models

**DOI:** 10.64898/2026.12.03.26369625

**Authors:** Brittney Murray, Bryana J. Rivers, Kathryn Nunez, Crystal Tichnell, Carolyn Applegate, Emily E. Brown, Rebecca McClellan, Catherine Gordon, Andreas S. Barth, Casey Overby Taylor, Jeff Day, Lisa R. Yanek, Cynthia A. James

## Abstract

**Background:** Cardiovascular genetic test (GT) results are often critical to patient management, however access to cardiovascular genetic counseling (CVGC) is a rate-limiting step to guideline recommended care. Moving the time-intensive CVGC visit to after GT results are available, e.g. a posttest-only counseling model, may increase efficiency, but data are lacking on how this may impact patient outcomes.

**Methods:** Adults with a panel or family variant GT indication scheduling a first CVGC appointment were 1:1:1 randomized to pretest video education with an optional (efficiency arm) or required (flipped arm) phone call with a genetic counselor and planned posttest CVGC, or to standard pretest CVGC (SOC arm). Questionnaires were administered at baseline (Q1), post-education (Q2), 2-weeks after GT result disclosure (Q3), and 6-months post-disclosure (Q4). Prespecified primary trial outcomes were change in empowerment Q1-Q3 (GCOS-24), anxiety at Q4 (HADS anxiety subscale), and direct CVGC time. Secondary outcomes included days to GT result.

**Results:** 393/767 (51.2%) eligible patients (mean 51.1±14.9 years) consented. Most (350/393, 89.1%) completed GT. Empowerment increased (ΔGCOS-24 Q1-Q3: +9.29±16.1, p<0.001) with no difference in extent of increase across study arms (p=0.77) or GT result types (p=0.38) in multivariable linear regression (panel GT indication). Anxiety decreased overall (ΔHADSa Q1-Q4: −1.22±2.6, p<0.001) and there was no difference in anxiety at Q4 (mean 6.54±3.60) among study arms (p=0.19) controlling for GT result (p=0.48). Direct CVGC time (median 28 minutes [21, 37] overall) was significantly shorter in the intervention arms (p=0.004) in multivariable regression controlling for GT result (p=0.003). GT results were available sooner in the intervention arms (median 54 [35, 81] days efficiency, 60 [41, 99] flipped, 90 [73, 125] SOC; p<0.001).

**Conclusions:** Focusing CVGC time on the posttest visit can increase GC efficiency and improve time to GT results for patient care while maintaining important patient-reported benefits of CVGC.

Clinical Trial: <u>NCT05422573</u>, registered 6-14-22

## INTRODUCTION

Genetic testing (GT) is guideline recommended for diagnosis and management of a growing number of cardiovascular (CV) indications^1–3^. Increasingly, as genotype-phenotype correlations are strengthened, expedient GT results are needed to optimize precision medicine management in these patient populations. At the same time, cardiologists report a lack of familiarity with appropriate ordering and interpretation of GT results, and most cardiovascular guidelines recommend that GT is performed in the context of expert genetic counseling (GC)^4^. In addition to facilitating accurate GT ordering and expert interpretation, cardiovascular genetic counseling (CVGC) has been shown to increase empowerment, decrease cardiac fear, ameliorate anxiety, and is theoretically linked with increased patient medical adherence^5, 6^. All of the above have resulted in a rapid expansion in the number of patients seeking CVGC, necessitating alternative GC service models to accommodate this rapidly expanding patient volume while maintaining the benefits of CVGC^7, 8^. Prioritizing GC time in a results-focused posttest GC visit, e.g. a posttest counseling model, is one attractive option.

Conventional pretest GC currently dominates much of GC practice. While some genetic counselors continue to have full pre and posttest GC appointments, standard practice in many settings is a pretest GC appointment followed by a short session to return GT results, often by telephone. Pretest counseling appointments are often lengthy, averaging longer than 45 minutes per the latest National Society of Genetic Counselors Professional Status Survey while posttest counseling is comparatively short, with the majority of appointments less than 15 minutes. Only one quarter of GCs report ever practicing using a posttest-only counseling model^9^. This emphasis on pretest GC emerged with early models for Huntington disease testing and GT done in conjunction with prenatal procedures associated with risk of fetal loss where there is potential for both psychosocial and physical (fetal) harm^10, 11^. Since then, studies have established that there is limited long-term psychosocial harm associated with learning GT results, particularly among adults tested for treatable conditions. As GT results are increasingly sought to guide management, the field has begun to question whether pretest GC should be required for all patients pursuing GT.^12, 13^

A posttest-only GC model may be well-suited to adult cardiology. Recent studies suggest that alternate models to one-to-one GC by a genetic counselor can achieve adequate pretest education across specialties^14–16^. We recently developed tailored online patient-facing cardiovascular GT education videos and showed they supported high levels of post-education GT knowledge and rates of informed choice comparable to standard pretest GC by a genetic counselor^16^. Furthermore, large multi-gene panels and exome/genome sequencing are increasingly the standard of care in cardiology and require less personalization in test ordering but increased complexity in interpretation and tailored communication posttest, tasks commonly performed by cardiovascular genetic counselors^17, 18^. Additionally, next steps and specific patient and family management implications are hypothetically more impactful in a tailored results-focused visit than a pretest visit spent discussing a variety of potential results or a short GT results discussion.

While a posttest CVGC model could potentially accelerate access to GT results needed for medical management and increase GC efficiency while also benefiting patients, data are lacking. Genome-first approaches used in some large-scale research projects and posttest GC models from oncology suggest patients have found posttest GC acceptable^19–23^. In cardiology, observational pre- and posttest GC studies for cardiac indications found similar increases in empowerment and greater reductions in cardiac fear among posttest GC patients^6, 24^. These observational studies, however, have not rigorously tested different cardiovascular GC models. Randomized clinical trials of GC models have been largely limited to oncology, primarily hereditary breast and ovarian cancer counseling^25^. It is unclear if their results are translatable.

To fill this gap, we conducted a three-arm parallel-group design randomized clinical trial (RESEQUENCE-GC) comparing two approaches of posttest results-focused CVGC involving a tailored pretest online video education with an optional [efficiency arm] or required [flipped arm] phone call with a genetic counselor followed by a posttest GC appointment to standard of care ([SOC]; pretest GC, test results by phone/electronic health record message). Herein we report the primary trial outcomes.

## METHODS

### Study Design and Setting

*RESEQUENCE-GC* (*Randomized clinical trial for the sequence of GC and testing to optimize efficiency, patient empowerment and engagement, and medical adherence for diverse cardiac GT indications*, <u>NCT05422573</u>, registered 6-14-2022) is a three-arm parallel-group design randomized trial to evaluate the effectiveness of shifting the primary genetic counselor-patient interaction from pretest to posttest for adults attending a first CVGC appointment. All elements of this study have been approved by the Johns Hopkins Medicine IRB. Informed consent was provided by study participants. A portion of deidentified data can be made available upon a written request to the PI.

The study aims included:

1. To compare the impact of pre vs posttest GC models on change in patient empowerment and engagement. We hypothesized the greatest increase in empowerment in the posttest counseling interventions.
2. To compare patient satisfaction with genetic counseling and generalized, cardiac-specific, and GT-specific psychosocial impact of GT among the arms. We hypothesized there would be no significant differences among arms.
3. To test whether there is an increase in efficiency attributable to the posttest GC models as measured by GC time and GT efficiency. We hypothesized the posttest model would decrease direct GC time, increasing efficiency.

### Recruitment and Randomization

Participants were recruited from new adult patients scheduling a GC appointment for a cardiovascular GT indication at the Center for Inherited Heart Disease (CIHD) clinics at Johns Hopkins Hospital in Baltimore, Maryland from 12/20/2022-8/15/2025. Recruitment and enrollment procedures for RESEQUENCE-GC have been previously described^16^.

Briefly, adults being scheduled for a first outpatient CVGC appointment were invited to participate in RESEQUENCE-GC based on the following eligibility criteria: 1) 18+ years, 2) English as a primary language, 3) referred for cardiomyopathy/arrhythmia or familial hypercholesterolemia genetic testing including either next generation sequencing (NGS) panel testing or family-specific variant testing (FVT), 4) their upcoming CVGC appointment was at least four weeks away, and 5) they did not have medical insurance that required GC prior to GT for coverage. GC visits were scheduled to be attended in person or via video telemedicine by patient preference and clinical indication as done usually in clinical care; no changes to usual clinical protocols were made. GC and GT were clinically billed as usual.

Interested, eligible participants were connected with a study coordinator for oral consent for randomization. Participants were then 1:1:1 block randomized via a REDCap-based randomization list with a block size of 8 to one of three study arms stratified by genetic test indication (NGS panel vs. FVT) with members of a family allocated to the same arm. Immediately following randomization, participants were sent a welcome email including a web link that directed them to their e-consent form (consenting to data collection) and online baseline questionnaire (Q1). Participants were offered a $200 Amazon® gift card for completing the study and were reassured a gift card would be provided regardless of GT choice.

### Intervention and Genetic Counseling

Protocols for genetic test education and counseling in each of the three study arms were as follows:

### Standard of Care (SOC) Arm

In this arm, consented participants participated in a typical GC process including a pretest GC appointment, GT ordered if chosen, and posttest results returned by phone call or EHR message as is usual practice.

### First Intervention Group-Flipped Arm

In this arm, participants watched a pretest educational video tailored to their clinical indication (cardiomyopathy/arrhythmia or potential familial hypercholesterolemia) and genetic testing context (NGS panel or FVT). Educational video development, formative evaluation, and performance of the videos in this trial have been previously described^16^. Video education was followed by a *required* brief follow up phone call with a genetic counselor to review topics, answer questions, and consent to GT. A GT order was placed and kit mailed for sample collection. The pre-scheduled posttest CVGC visit included discussion of GT results, along with obtaining a three-generation pedigree, medical management implications, and discussion of any additional recommended GT, if applicable.

### Second Intervention Group-Efficiency Arm

This arm mirrored the flipped arm, except the phone call with a genetic counselor was optional. Participants had the option to contact a genetic counselor with questions at any time, however, it was not required to continue with GT. As previously described, these calls were rarely utilized^16^. Participants could consent to GT after viewing the educational video.

In all arms GC was provided by four board-certified genetic counselors with a range of 5-15 years of experience in CVGC specifically. Genetic counselors were instructed to continue standard practice in the SOC arm. For intervention arms the study team and clinical genetic counselors co-developed a checklist for counseling topics to include in each posttest visit: review of testing and purpose, results disclosure and interpretation, three-generation pedigree, discussion of results in the context of family history, medical follow up, any recommendations for additional GT, and next steps for clinical care for patient or family. If an intervention arm participant did not complete pretest education or return their GT kit prior to their prescheduled posttest GC appointment, clinical care was carried out as a pretest appointment with the genetic counselor conducting a visit tailored to the clinical situation.

### Questionnaire Administration

Participants were sent questionnaires at four separate time points. The baseline questionnaire (Q1) launched immediately after participants completed their e-consent form. Participants were invited to complete the post-education questionnaire (Q2) via email with a web link to the questionnaire after accepting or declining GT. Eligibility to complete Q2 ended when GT results were returned. An invitation to complete Q3 was likewise sent by email 2 weeks following GT results disclosure. Finally, email invitations to complete Q4 were sent 6 months after GT result disclosure. For all questionnaires four reminder emails were sent at 3-day intervals. The study coordinator made a reminder call for nonrespondents to Q4. Questionnaire content is listed in **Supplemental Table 1**.

### Measures and Outcomes

#### Clinical and demographic data

Demographic data including age, race, ethnicity, and sex were initially collected from the medical record as part of recruitment with self-reported gender, ethnicity, and highest level of education subsequently collected in Q1. Reason for referral, clinical diagnosis, type of GT indicated (NGS panel vs. FVT), GT results, and dates of GT ordered, resulted, and counseled were obtained from participants’ cardiology records. GT results were categorized as positive if any pathogenic or likely pathogenic variant was identified, even if additional variants of uncertain significance (VUS) were identified, VUS if only uncertain variant(s) were identified, and negative if no pathogenic/likely pathogenic/VUS variant was identified. The negative category included benign reportable variants.

#### Patient-reported Outcomes (Aims 1 and 2)

Patient-reported outcomes were selected based upon the theoretical framework of the Reciprocal Engagement Model of GC, including 17 goals of GC, which were assembled later into broad domains of existing behavioral and communication models as the basis for a GC process framework (FOCUS-GC)^26, 27^. We were also guided by studies of CVGC outcomes and of adaptation to inherited heart disease, studies of the psychological and behavioral impact of GT, and the collective clinical experience of the study team^6, 28, 29^.

##### Primary Patient-reported Outcomes

Empowerment was measured on the Genetic Counseling Outcome Scale (GCOS-24), a 24-item Likert scale with a 7-item response set^30^, Cronbach’s α of 0.87. The primary outcome for Aim 1 was change in empowerment associated with CVGC measured by the change in GCOS-24 score from Q1-Q3 (baseline to two weeks post GT results disclosure). The Hospital Anxiety and Depression Scale (HADS) was used to assess anxiety and depression symptoms. The HADS contains 14 items measured on a 4-point Likert scale (Cronbach’s α 0.88) and has been used successfully in an adult CVGC population at our center^31^. The primary Aim 2 outcome was posttest generalized anxiety measured by the HADS anxiety (HADSa) subscale score at Q4 (6-months post GT results disclosure).

##### Secondary Patient-reported Outcomes

The secondary patient-reported Aim 1 outcome was change in activation from Q1-Q3 measured with the Patient Activation Measure (PAM), a widely accepted patient activation measure (Cronbach’s α 0.80)^32, 33^. Secondary Aim 2 outcomes included change in generalized and cardiac-specific anxiety. Change in generalized anxiety was operationalized as change in HADSa score from Q1-Q4. To characterize change in cardiac anxiety, we used the Cardiac Anxiety Questionnaire (CAQ), an 18-item measure with three subscales: avoidance, attention, and fear, which has been used widely in measuring anxiety in cardiology patients (Cronbach’s α 0.83)^34, 35^. We also characterized patient-reported feelings about GT as measured with The Feelings About genomic Testing Results (FACToR) scale, a 12-item scale with 4 subscales (negative emotions, positive feelings, uncertainty, privacy-Cronbach’s α 0.78, 0.72, 0.69, and 0.66 respectively)^36, 37^. Satisfaction with GC was measured with the GC Satisfaction Scale, a 6-item Likert scale (Cronbach’s α 0.90) (GCSS)^38^.

#### GC and GT Efficiency Outcomes (Aim 3)

Total direct genetic counseling time (measured in minutes) as documented in the genetic counseling note for the GC appointment was the primary efficiency (Aim 3) outcome. GC time was selected as the primary outcome because time spent by the genetic counselor in 1:1 counseling is the factor most directly limiting increased CVGC capacity, and hence limiting the number of patients accessing CVGC services and critical GT results^39^. Secondary efficiency outcomes included time to GT ordered, time to GT result available, and time to GT result disclosed each measured in days. These were calculated using time from first contact to the program to GT order date, result date on the GT report, and disclosure date as documented in the clinical record, respectively.

#### Statistical Analysis Plan

Statistical analyses were performed as “intention to treat.” All participants with data available for an outcome measure were included and analyzed according to the arm to which they were randomized regardless of compliance with study activities. The statistician (LY) and study PI were blinded to study group during analysis.

Demographic and clinical characteristics were summarized using descriptive statistics including frequencies and proportions, means with standard deviations or medians with 25^th^ and 75^th^ percentiles and ranges. Scale and subscale scores were summarized. Complete case analysis methods were used with no imputation performed. The normality of all continuous variables, including change scores, was examined visually and tested by the Kolmogorov–Smirnov test. The extent of change in scale and subscale scores between two timepoints was assessed via paired t-tests or paired sign rank tests as appropriate. To determine associations between categorical variables, chi-square or Fisher’s exact tests were used. Bivariate associations between continuous variables (including the primary and secondary study outcome measures) and categorical variables (including randomization arm) were tested using ANOVA or Kruskal-Wallis tests as appropriate.

Per our prespecified analytic plan, regression analyses to evaluate effect of the posttest counseling interventions included study arm and any variable that was not randomly distributed among randomization groups and also associated with the outcome (p<0.05) as well as GT result category (positive, negative, VUS). Non-normally distributed outcomes were Winsorized at the 1^st^ and 99^th^ percentiles for linear regressions. To determine if there was a difference among arms and continuous primary and secondary outcomes, as prespecified we used linear regression models where the outcome was the dependent variables and the three intervention arms as categorical variables with the SOC arm as the reference category. Potential confounding factors under consideration (race, sex, education, GT result, and diagnosis) were examined and addressed during development of the final multivariable models. All regression analyses were performed stratified by GT indication. As the FVT indication group included related family members, generalized estimating equation (GEE) linear or logistic regression models were run to account for within-family clustering. Due to small cohort size, adjustment only for GT result was performed in the FVT indication group. Model diagnostics including normality of linear residuals, goodness of fit, and absence of heteroskedasticity, influence, leverage and multicollinearity were examined and confirmed for all models. Analyses were conducted in SAS (v9.4, SAS Institute Inc., Cary, NC). A p value <0.05 was considered statistically significant in all analyses.

##### Statistical Power

Statistical power was calculated for the primary outcome GCOS-24 change Q1-Q3 assuming a sample size of 306 participants with a NGS panel GT indication based on normal distribution and previously observed change in GCOS-24 pre-post CVGC at our center^6^. We anticipated 80% power to detect a difference in change in GCOS-24 score of 6.7 points between standard of care arm and each intervention arm for NGS panel testing at a two-sided 0.05 significance level. For the aim 2 primary outcome, HADSa score at Q4, statistical power was similarly calculated based on HADSa scores in our pilot study. We expected 80% power to detect a meaningful difference in HADSa scores (1.6 between study arms) at two-sided 0.05 significance level in the NGS panel GT indication group.

## RESULTS

### Study Population

Figure 1 summarizes RESEQUENCE-GC enrollment, randomization, and completion of study activities. From among 767 eligible patients, 665 (86.7%) expressed interest in learning more about participating, 469 (61.1%) completed oral consent and were randomized, and 395 (51.4%) completed e-consent. Two quickly rescinded consent resulting in a final study population of 393 (51.2% enrolled of those eligible). As shown in **Supplemental Table 2**, initially interested participants were significantly older (p=0.0028) with no difference by sex, race, or ethnicity. In contrast, among those interested, patients who eventually enrolled in RESEQUENCE-GC, were younger (p=0.020), and disproportionately female (p=0.031) and were recorded as White in the electronic health record (p<0.001), while patients identified as Black were significantly less likely to enroll (p<0.001).

**Figure 1:**
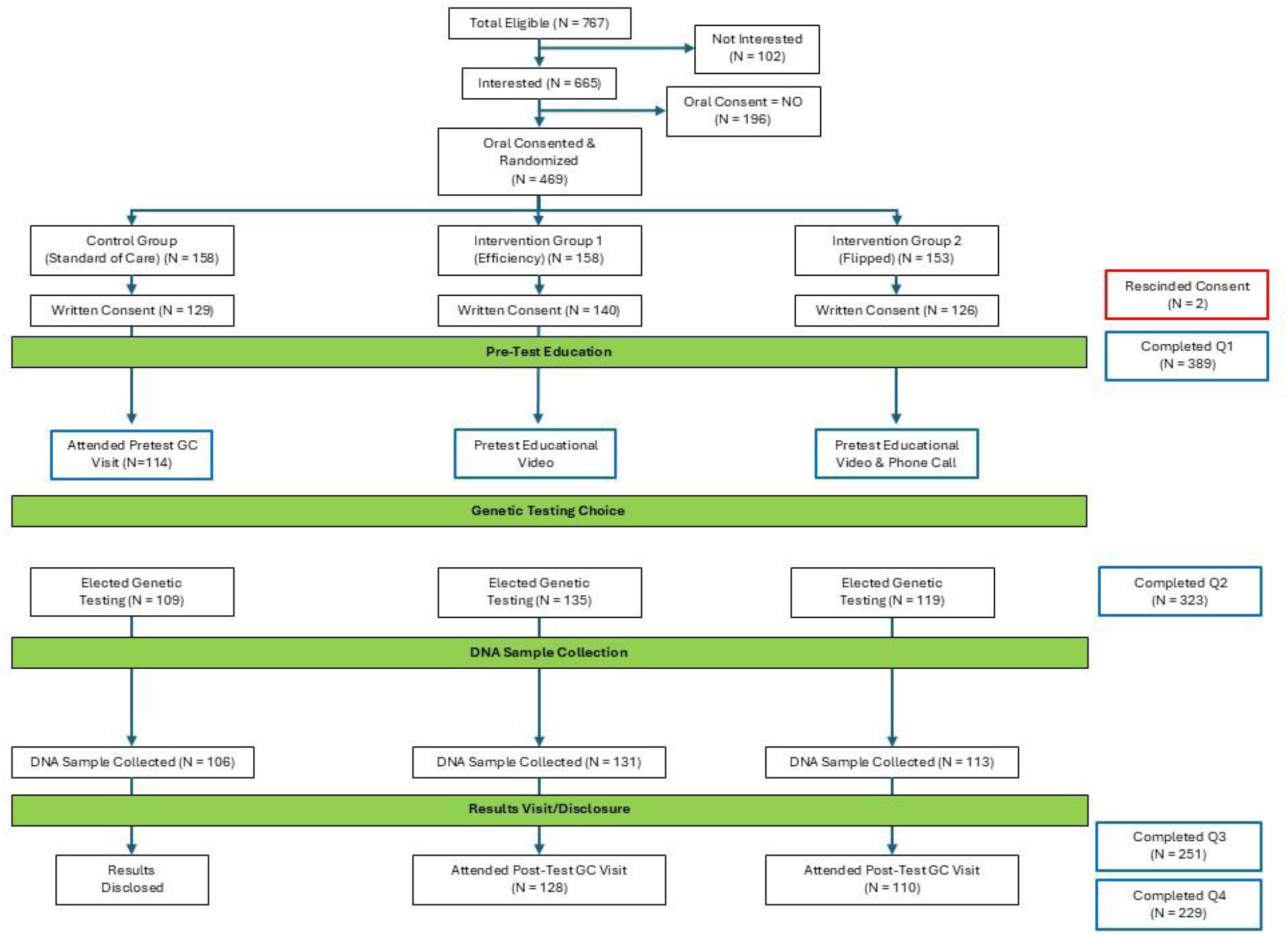
Flow Chart of Study Recruitment and Randomization. From among 767 eligible patients during the study period, 469 were consented and randomized into the 3 randomization groups: standard of care, and two intervention arms: efficiency arm, flipped arm.

Clinical characteristics and demographics of enrolled participants are summarized in **Table 1**. Most participants were White (282, 71.8%) or Black (75, 19.1%) with a mean age of 51.1(±14.9 years). Level of education was relatively high with approximately equal groups of participants with less than a bachelor’s degree (132, 33.7%), a bachelor’s degree (115, 29.3%), and any graduate degree (145, 37.1%). The most common clinical indication for referral was familial hypercholesterolemia (FH) (122, 31.0%), followed by hypertrophic cardiomyopathy (101, 25.7%). Most participants were referred for NGS panel GT (351, 89.3%) with the remainder referred for family variant testing (FVT) (42, 10.7%). There were no significant differences in demographic or clinical characteristics or GT indication among arms, suggesting adequacy of randomization (**Table 1**).

**Table 1:** Participants’ Clinical Characteristics Stratified by Study Arm.

| **Characteristic** | **Total Study (N=393)** | **Arm 1: SOC (N=129)** | **Arm 2: Flipped (N=125)** | **Arm 3: Efficiency (N=139)** |  |
|  | **Mean ±SD** | **Mean ±SD** | **Mean ±SD** | **Mean ±SD** | **P value** |
|---|---|---|---|---|---|
| Age (years) | 51.1 ±14.9 | 51.8 ±13.8 | 50.9 ± 15.4 | 50.6 ±15.6 | 0.81 |
|  | **N (%)** | **N (%)** | **N (%)** | **N (%)** | **P value** |
| Male | 165 (42.0) | 65 (50.4) | 48 (38.4) | 52 (37.4) | 0.11 |
| ***Race*** |  |  |  |  |  |
| Black or African American | 75 (19.1) | 25 (19.4) | 26 (20.8) | 24 (17.3) | 0.37 |
| White | 282 (71.8) | 97 (75.2) | 82 (65.6) | 103(74.1) |  |
| Asian | 19 (4.8) | 3 (2.3) | 10 (8.0) | 6 (4.3) |  |
| Other | 17 (4.3) | 4 (3.1) | 7 (5.6) | 6 (4.3) |  |
| ***Ethnicity*** |  |  |  |  |  |
| Hispanic | 14 (3.6) | 6 (4.7) | 4 (3.2) | 4 (2.9) | 0.79 |
| ***Diagnosis*** |  |  |  |  |  |
| ACM + ARVD/C | 35 (8.9) | 14 (10.9) | 6 (4.8) | 15 (10.8) | 0.50 |
| Brugada+CPVT+LongQT | 10 (2.5) | 4 (3.1) | 4 (3.2) | 2 (1.4) |  |
| DCM | 77 (19.6) | 23 (17.8) | 20 (16.0) | 34 (24.5) |  |
| HCM | 101(25.7) | 34 (26.4) | 33 (26.4) | 34 (24.5) |  |
| FH | 122 (31.0) | 38 (29.5) | 44 (35.2) | 40 (28.8) |  |
| Other / family history | 48 (12.2) | 16 (12.4) | 18 (14.4) | 14 (10.1) |  |
| ***Education*** *(n=1 missing from Efficiency arm)* |  |  |  |  |  |
| No Bachelor's degree | 132 (33.7) | 41 (31.8) | 41(32.8) | 50 (36.2) | 0.47 |
| Bachelor's degree | 115 (29.3) | 45 (34.9) | 36 (28.8) | 34 (24.6) |  |
| Any graduate degree | 145 (37.0) | 43 (33.3) | 48 (38.4) | 54 (39.1) |  |
| *Type of Testing Indicated* |  |  |  |  |  |
| Next Generation Sequencing Panel | 351 (89.3) | 113 (87.6) | 118 (94.4) | 120 (86.3) | 0.08 |
| Family Variant Testing | 42 (10.7) | 16 (12.4) | 7 (5.6) | 19 (13.7) |  |

Abbreviations include SD=standard deviation, ACM=arrhythmogenic cardiomyopathy, ARVD/C=arrhythmogenic right ventricular dysplasia/cardiomyopathy, CPVT=catecholaminergic polymorphic ventricular tachycardia, LQTS=long QT syndrome, DCM=dilated cardiomyopathy, HCM=hypertrophic cardiomyopathy, FH=familial hypercholesterolemia, NGS=next generation sequencing

### Genetic Testing

Among the overall 393 RESEQUENCE-GC participants, 350 (89.1%) completed GT (106 [82.2%] SOC, 113 [90.4%] flipped,131 [94.2%] efficiency, p=0.12). Sixty-six (19.0%) received positive results with at least one disease-associated cardiovascular P/LP variant, 223 (63.7%) received negative results, and 61 (17.4%) had one or more variants of uncertain significance only, with no difference in the distribution of GT result types across study arms (p=0.64). An additional 13 participants (3.3%) elected GT after pretest education and a genetic test was ordered, but the patient did not submit a sample for testing (3 [2.3%] SOC, 6 [4.8%] flipped, 4 [2.9%] efficiency, p=0.58).

### Genetic Counseling

Overall, 352 (89.6%) participants attended their GC appointment with no difference in likelihood of attendance across study arms (114 [88.4%] SOC, 110 [88.0%] flipped, 128 [92.1%] efficiency, p=0.32). Among the 128 efficiency arm participants who attended GC, 8 appointments included elements other than posttest counseling because pretest education had not been completed (N=4), GT results were pending (N=2), or GT was declined (N=2). Among the 110 flipped arm participants who attended GC, 19 appointments were not posttest visits secondary to not completing pretest education (N=15), pending GT orders (N=3), or declining GT (N=1). These individuals were classified by their randomization assignment in the analyses that follow per the pre-specified “intention to treat” analysis plan.

### Patient-reported Outcomes (Aims 1 and 2)

Primary and secondary Aim 1 and 2 outcomes stratified by randomization arm are summarized in **Table 2**. Primary trial outcomes were change in GCOS-24 score from Q1-Q3 and HADS anxiety (HADSa) subscale score at Q4. Secondary outcomes included: change in PAM from Q1-Q3, change in HADSa from Q1-Q4, and change in overall CAQ score from Q1-Q4. Exploratory outcomes included: FACtoR scale scores at Q4 and GCSS score at Q3.

**Table 2:** Primary and Secondary Patient-reported Study Outcomes Stratified by Study Arm.

| **Study Outcome** |  | **Overall** |  |  | **Standard of Care Arm** |  |  | **Flipped Arm** |  |  | **Efficiency Arm** |  |  | **Difference Among Arms** |
|  |  | N | Mean (SD) or Median [25th, 75th] | P value for change |  | Mean (SD) or Median [25th, 75th] | P value for change | N | Mean (SD) or Median [25th, 75th] | P value for change | N | Mean (SD) or Median [25th, 75th] | P value for change | P value (ANOVA or KW) |
|---|---|---|---|---|---|---|---|---|---|---|---|---|---|---|
| **GCOS-24 Change Q1-Q3** | **Primary Outcome** | 251 | 9.29 ±16.1 | p<0.001 | 70 | 10.44 ±14.9 | p<0.001 | 82 | 7.28 ±16.2 | p<0.001 | 99 | 10.14 ±16.8 | p<0.001 | 0.39 |
| **HADSa score at Q4** | **Primary Outcome** | 226 | 6<br>[4,8] |  | 64 | 6<br>[4, 8] |  | 74 | 7<br>[5, 9] |  | 88 | 6<br>[4,8] |  | 0.17 |
| **PAM Change Q1-Q3** | **Secondary Outcome** | 195 | 5.08 ±15 | p< 0.001 | 47 | 7.12±14 | p<0.001 | 65 | 4.21±13.2 | p<0.001 | 83 | 4.39±17.1 | p=0.03 | 0.87 |
| **HADSa Change Q1-Q4** | **Secondary Outcome** | 226 | -1.2± 2.6 | p<0.001 | 64 | -1.47± 2.2 | p<0.001 | 74 | -0.8±2.3 | p=0.004 | 88 | -1.39± 3 | p<0.001 | 0.47 |
| **CAQ Change<br>Q1-Q4** | **Secondary Outcome** | 226 | -0.1<br>[-0.3, 0.2] | p=0.003 | 64 | -0.1<br>[-0.3, 0.2] | p=0.10 | 74 | 0.1<br>[-0.2, 0.2] | p=0.14 | 88 | -0.1<br>[-0.3, 0.2] | p=0.03 | 0.84 |
| **GCSS at Q3** | **Exploratory Outcome** | 248 | 4.7 [4, 5] |  | 69 | 4.5 [3.8, 5] |  | 81 | 4.7 [4, 5] |  | 98 | 4.8 [4.2, 5] |  | 0.32 |
| **FACToR scale score Q4** | **Exploratory Outcome-Negative emotions** | 225 | 1 [0, 3] |  | 63 | 1 [0,3] |  | 74 | 1 [0.3] |  | 88 | 1 [0.3] |  | 0.75 |
|  | **Positive Feelings** | 225 | 7 [4, 10] |  | 63 | 7 [3, 10] |  | 74 | 7.5 [4, 11] |  | 88 | 7 [4, 10] |  | 0.23 |
|  | **Uncertainty** | 225 | 3 [1, 5] |  | 63 | 3 [1, 6] |  | 74 | 3 [1, 5] |  | 88 | 3 [2, 5] |  | 0.74 |
|  | **Privacy Concerns** | 225 | 0 [0, 2] |  | 63 | 0 [0,2] |  | 74 | 0 [0, 1] |  | 88 | 0 [0,2] |  | 0.37 |

Abbreviations include: GCOS-24=Genetic Counseling Outcome Scale, PAM=Patient Activation Measure, HADS=Hospital Anxiety and Depression Scale, CAQ=Cardiac Anxiety Questionnaire, GCSS=Genetic Counseling Satisfaction Scale, FACToR= The Feelings About genomiC Testing Results scale, SD=standard deviation, ANOVA=Analysis of Variance test, KW= Kruskal-Wallis test

#### Primary Patient-reported Outcomes

There was a significant increase in GCOS-24 score (empowerment) from Q1 to Q3 overall (mean increase 9.29±16.1, p<0.001) and in each study arm (p<0.001 in all arms). As demonstrated in **Figure 2**, there was no difference in extent of increased empowerment Q1-Q3 among study arms (p=0.39) in bivariate analysis.

**Figure 2:**
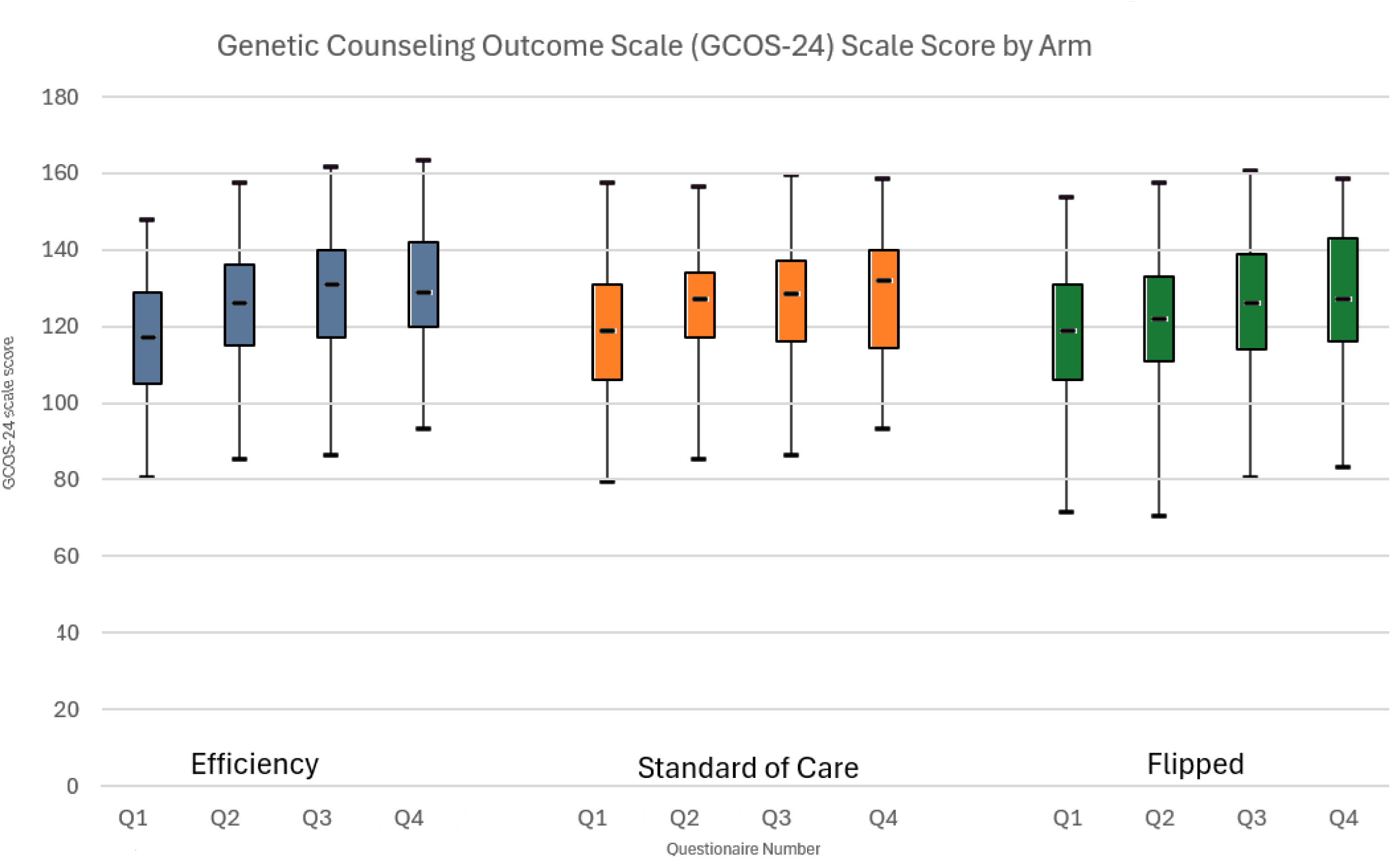
Genetic Counseling Outcome Scale (GCOS-24) Score by Study Arm over Study Period. Across each study arm, mean GCOS-24 scale score increased at each questionnaire time point (Q1 baseline, Q2 post-education, Q3 post-result, and Q4 6-month follow-up). There were no significant differences in either the GCOS-24 scores or changes in GCOS-24 score among the arms at any timepoint.

Likewise, as shown in **Table 2** while anxiety (HADSa subscale) was prevalent at baseline (mean 7.77±3.94 at Q1), it decreased significantly (−1.22±2.6, p<0.001) and was only mildly elevated at Q4 (mean 6.54±3.60) with no significant difference in HADSa score at Q4 across arms (p=0.17). Notably, empowerment increased more in patients presenting for FVT than for individuals with a NGS panel GT indication (15.3±15.1 GCOS-24 scale increase FVT vs. 8.35±16.1 NGS panel, p=0.02). In contrast, there was no difference in anxiety (HADSa) at Q4 between patients presenting for NGS panel (6.45±3.58) vs. FVT GT (7.13±3.75) (p=0.33).

Following the prespecified analytic plan, we stratified the population by GT indication for definitive regression analyses of trial results. No demographic or clinical variables were entered into the final regression models as none met inclusion criteria for either primary patient-reported outcome. Consistent with results of bivariate analyses, for both patients with a NGS panel GT indication (**Table 3**) and those with a FVT indication (**Supplemental Table 3**) there were no significant differences in GCOS-24 score change from Q1-Q3 among the arms. There was also no difference in anxiety (HADSa score at Q4) by study arm or by genetic test result for patients with either GT indication (**Table 3**, **Supplemental Table 4**). For patients with a NGS panel GT indication, no interactions of extent of GCOS-24 change Q1-Q3 or HADSa scale score at Q4 with any clinical or demographic variable were significant, suggesting the impact of study arm assignment did not differ based on these patient characteristics.

**Table 3:** Primary Patient-Reported Outcomes Multivariate Linear Regressions (NGS panel indication)

| **Change in Empowerment Q1-Q3 (GCOS-24)** | **Estimate (SE)** | **P-value** |
|---|---|---|
| Study arm (reference: SOC) |  |  |
| Efficiency | 0.48 (2.62) | 0.85 |
| Flipped (phone call required) | -3.18 (2.61) | 0.22 |
| Genetic test result (reference: VUS) |  |  |
| Negative | 3.65 (2.73) | 0.18 |
| Positive | 2.41 (3.51) | 0.49 |
| **Anxiety at Q4 (HADSa)** |  |  |
| Study arm (reference: SOC) |  |  |
| Efficiency | 0.49 (0.65) | 0.44 |
| Flipped (phone call required) | 1.08 (0.66) | 0.1 |
| Genetic test result (reference: VUS) |  |  |
| Negative | -0.59 (0.66) | 0.37 |
| Positive | 0.30 (0.85) | 0.73 |

Abbreviations include: GCOS-24=Genetic Counseling Outcome Scale, HADSa=Hospital Anxiety and Depression Scale (Anxiety subscale), NGS=Next Generation Sequencing, SE=Standard Error, SOC=Standard of Care.

#### Secondary Patient-reported Outcomes

For the secondary outcomes, in bivariate analyses (also shown in **Table 2**), patient activation (PAM) significantly increased overall from Q1-Q3 (5.08±15.0; p<0.001) and there was no difference in extent of increase in PAM scale score among study arms (p=0.43). Similar to what we observed for generalized anxiety (HADSa), cardiac anxiety (CAQ) decreased modestly over the study period (−0.1 [−0.3, 0.2], p=0.003). There was no difference in extent of decrease in either generalized or cardiac-specific anxiety across study arms. GC satisfaction was high overall (4.7 [4, 5] median GCSS score) and did not significantly differ across arms (p=0.32). Psychosocial impact of GT (FACToR score) was also similar across study arms. Specifically, there were no significant differences among arms in median FACToR construct scores including negative emotions (1, [0,3]), positive feelings (7, [4,10]), uncertainty (3, [1,5]), or privacy concerns (0, [0,2]) with p-values across arms p=0.75, p=0.23, p=0.74, and p=0.37, respectively. Similar to the primary outcomes, regression analyses controlling for GT result and stratified by NGS panel vs. FVT indication confirmed no association of study arm with extent of change in generalized or cardiac specific anxiety (**Supplemental Table 5)**.

### Efficiency Outcomes

**Figure 3** summarizes GC and GT efficiency metrics for each study arm. For the primary outcome of direct GC time, CVGC visits included a median 28 [21, 37] minutes of direct GC time overall with the intervention arms associated with significantly less direct patient-facing time. Genetic counselors spent a median 27 [IQR 20, 34] minutes providing GC in the efficiency arm, 25 [20, 35] minutes in the flipped arm, and 30 [25, 43] minutes in the SOC arm (p=0.0003, Kruskal Wallis). Notably, genetic counselors spent more time counseling VUSs compared to either positive or negative GT results: median 27 [22.5, 32] minutes for positive results, 26 [20, 36.5] minutes for negative results, and 30 [28, 45] minutes in sessions with a VUS identified (p=0.0007). Unsurprisingly, direct GC time was also longer in patients with NGS panel GT indications (median 29 [22, 40] minutes) than for FVT (median 20.5 [17, 29]). In multivariable linear regression (**Table 4**) stratifying the population by GT indication (NGS panel vs. FVT), the intervention arms remained associated with shorter GC visits for NGS panel testing with similar effect sizes but loss of statistical significance for the FVT indication due to the small sample size (**Supplemental Table 6**).

**Figure 3:**
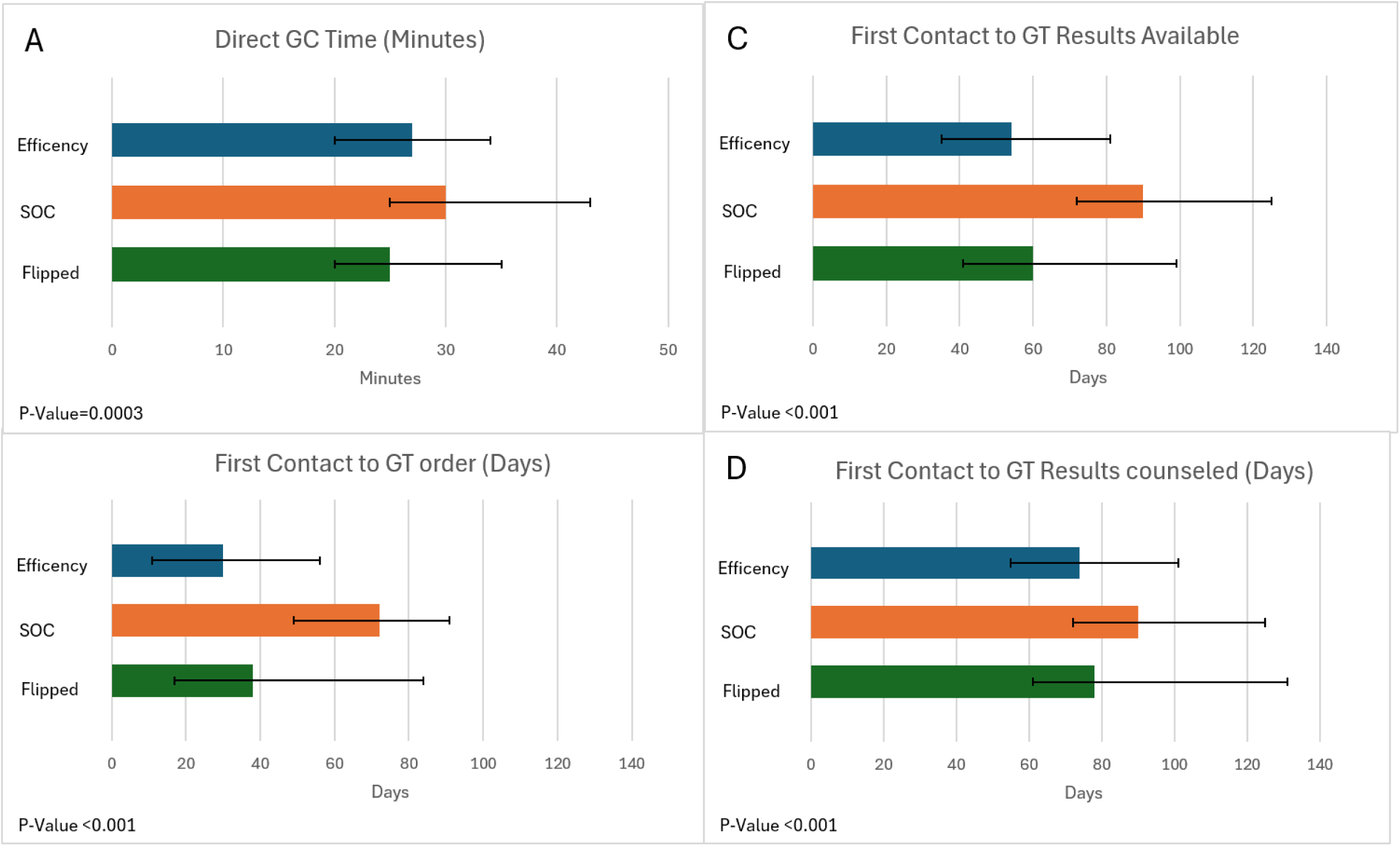
Efficiency Outcomes Among Arms. Direct face to face genetic counseling (GC) time was shorter in the intervention arms compared to standard of care (SOC), p=0.0003 (panel A). The intervention arms were also associated with faster genetic testing (GT) with fewer days from first contact with the patient to GT ordered (panel B), first contact to medically useful GT result available (panel C), and first contact to GT result counseled (panel D) (all p<0.001).

**Table 4:**
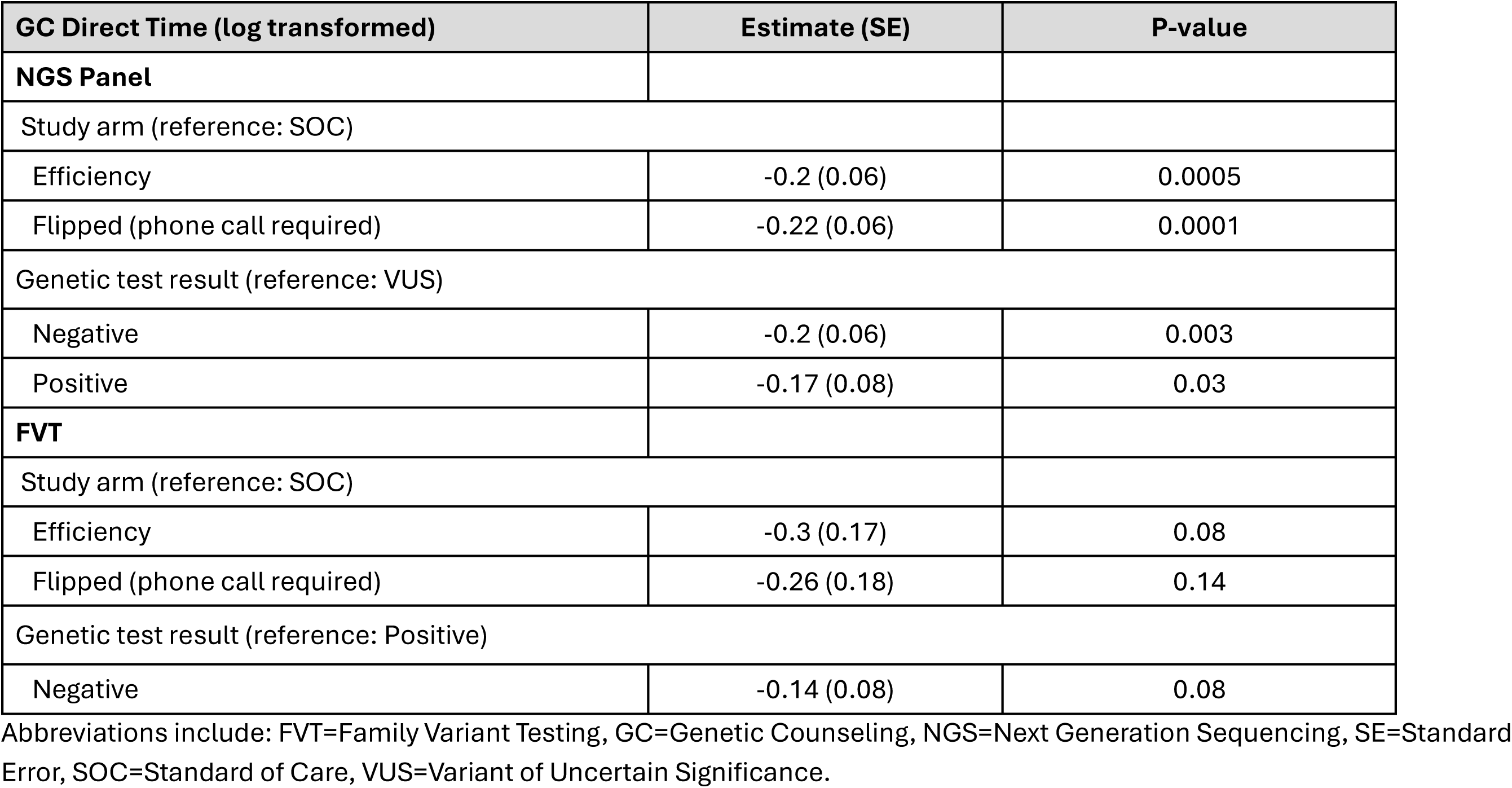
Efficiency Outcomes Multivariate Linear Regressions (log transformed)

| **GC Direct Time (log transformed)** | **Estimate (SE)** | **P-value** |
|---|---|---|
| **NGS Panel** |  |  |
| Study arm (reference: SOC) |  |  |
| Efficiency | -0.2 (0.06) | 0.0005 |
| Flipped (phone call required) | -0.22 (0.06) | 0.0001 |
| Genetic test result (reference: VUS) |  |  |
| Negative | -0.2 (0.06) | 0.003 |
| Positive | -0.17 (0.08) | 0.03 |
| **FVT** |  |  |
| Study arm (reference: SOC) |  |  |
| Efficiency | -0.3 (0.17) | 0.08 |
| Flipped (phone call required) | -0.26 (0.18) | 0.14 |
| Genetic test result (reference: Positive) |  |  |
| Negative | -0.14 (0.08) | 0.08 |

Abbreviations include: FVT=Family Variant Testing, GC=Genetic Counseling, NGS=Next Generation Sequencing, SE=Standard Error, SOC=Standard of Care, VUS=Variant of Uncertain Significance.

The intervention arms were also associated with a more rapid GT process with fewer days to test ordered (median 30 [(11, 56]) efficiency, 38 [17, 84) flipped, vs. 72 [49, 91) SOC; p<0.001); to GT available (median 54 [35, 81) days efficiency, 60 [41, 99] flipped, vs. 90 [73, 125] SOC; p<0.001); and to GT result counseled (median 74 [52, 100] days efficiency, 78 [61, 131] flipped, vs. 104 [85, 151] SOC; p<0.001), displayed in **Figure 3**. In multivariable regression both intervention arms were associated with significantly shorter durations to GT ordered, GT resulted, and GT results counseled for both GT indications (**Supplemental Table 7**).

## DISCUSSION

As data accumulates showing benefits of gene-specific management, the need for GT in those with cardiovascular conditions continues to escalate. Multiple studies have established poor uptake rates for GT in these patients however, and cardiologists faced with a constantly changing variant interpretation landscape continue to cite lack of access to GCs as a significant barrier to GT^4, 40, 41^. Therefore, it is critical to identify ways to expedite both the CVGC process and increase efficiency of genetic counselors to upscale accessibility. The traditional model of CVGC with a comprehensive pretest visit prior to GT ordering may no longer be necessary or applicable in the age of precision medicine^12^. At the same time, evidence has also shown the independent value of genetic counselors in the multidisciplinary care of these patients, therefore it is critical to ensure that efforts at efficiency do not compromise care and impact patient outcomes negatively^6, 29^.

This study is the first randomized trial of CVGC assessing effectiveness of pre vs posttest counseling models. It provides vital evidence that there indeed do seem to be effective ways to increase CVGC efficiency and decrease time to medically-useful GT results all while not compromising patient-reported benefits of CVGC. It confirms and extends previous work in other specialty areas showing that prioritizing GC time for pretest visits may not be necessary in the genomic age. Previous studies examining streamlined pretest education in genome or large-scale sequencing show that most participants felt informed and that they made an appropriate testing decision^12, 42^. Additionally, in the oncology genetics field, there is emerging evidence from trials that also suggest that no psychological harms result from limiting, replacing, or eliminating the pretest counseling visit^22, 23^. Similar studies have not been conducted in cardiogenetics, however.

In RESEQUENCE-GC we tested two GC interventions in CVGC by adjusting the timing of the genetic counseling visit to after the GT result. This was accomplished without sacrificing informed consent for GT by including a genetic counselor-developed pretest education video that supported high levels of GT knowledge and high rates of informed GT decision-making^16^. In the two intervention arms compared to SOC, participants reported no differences in extent of increased empowerment and no difference in level of posttest anxiety, even when controlling for GT result. While we had hypothesized that posttest GC could positively impact change in empowerment, this was not observed, rather there were no significant differences. This finding nonetheless solidifies that the significant improvement shown in reduced direct GC time and reduced time to medically-useful GT results in this study did not come at the cost of negatively impacting patient-reported CVGC benefits. It is also notable that there is an initial dip in the GCOS-24 score (empowerment) in the first quarter of the flipped arm. This, coupled with previous evidence published noting a lack of significant questions or concerns in the required pretest phone call and the low uptake of these phone calls in the efficiency arm confirms that requiring a pretest phone call may indeed be hindering the process, and that for many patients, the pretest video and efficiency model, with the option rather than requirement for a phone call, may result in the greatest gains in efficiency and patient-reported outcomes^16^. The efficiency model also had the highest GT uptake.

This study was the first in CVGC to trial a posttest counseling model and therefore is not without limitations. This study only measured direct counseling time, although other aspects of the CV genetic counselors’ roles contribute to efficiency. While it was not within the scope of this study to embed a time study to assess the total burden of GC time to address total GC efficiency, this would be important to assess in future studies. As many precautions as possible were taken to not have any impact on usual clinical care, however, it is possible the financial incentive contributed to higher rates of GT uptake and CVGC visit attendance than may have been observed otherwise. This study was also not able to track long-term health outcomes of these patients. This was an overall educated, English-speaking patient population in a tertiary referral academic medical center, which is consistent with populations that usually attend CVGC visits and with patients seen as outpatients in our center. Future studies would ideally replicate these results in more diverse and more community-based populations.

### Conclusions and Future Directions

In exploring potential models of efficient CVGC, a posttest GC visit supplemented by a pretest education video designed by genetic counselors showed the same increase in patient empowerment and reduction in anxiety as the current SOC of GC while supporting high GT uptake. In addition to maintaining these benefits, this model decreased direct GC patient-facing time and time patients waited to receive a GT result, therefore accelerating access to these important results for medical decision making and management. Future studies will assess overall GC efficiency across the GC process, including all time involved. Natural language processing approaches have already been applied to assess relevant measures of GC efficiency, supporting its potential as a scalable approach to evaluate this outcome in the current setting^43^.

The data from the present study may lend some support to mainstreaming models in which GC involvement is limited to posttest. This study, however, is not considered mainstreaming because GC involvement occurred both pre and posttest. Future work will assess if these outcomes hold in a true mainstreaming model, which may even further increase efficiency.

## Data Availability

A portion of deidentified data can be made available upon a written request to the PI.

## Acknowledgments

The authors would like to thank the RESEQUENCE-GC Advisory Board, the Family Heart Foundation, Hope for ARVD, and the patients who participated in this study.

## Supplemental Material

Tables S1-S7

## Non-Standard Abbreviations and Acronyms

CAQ: Cardiac Anxiety Questionnaire
CVGC: Cardiovascular Genetic Counseling
FACToR: The feelings about genomic testing results scale
FVT: Family Variant Testing
GC: Genetic Counseling
GCOS-24: Genetic Counseling Outcome Scale
GT: Genetic Testing
HADS: Hospital Anxiety and Depression Scale
NGS: Next Generation Sequencing
RESEQUENCE-GC: Randomized clinical trial for the sequence of genetic counseling and testing to optimize efficiency, patient empowerment and engagement, and medical adherence for cardiac genetic testing indications

## REFERENCES

1. Wilde AAM, Semsarian C, Marquez MF, Sepehri Shamloo A, Ackerman MJ, Ashley EA, et al. European heart rhythm association (ehra)/heart rhythm society (hrs)/asia pacific heart rhythm society (aphrs)/latin american heart rhythm society (lahrs) expert consensus statement on the state of genetic testing for cardiac diseases. Heart Rhythm. 2022

2. Writing Committee M, Isselbacher EM, Preventza O, Hamilton Black J, 3rd, Augoustides JG, Beck AW, et al. 2022 acc/aha guideline for the diagnosis and management of aortic disease: A report of the american heart association/american college of cardiology joint committee on clinical practice guidelines. J Thorac Cardiovasc Surg. 2023;166:e182–e331

3. Ahmad Z, Agarwala A, Cuchel M, Barton Duell P, Hegele RA, Hudgins L, et al. Update on familial hypercholesterolemia: An expert clinical consensus from the national lipid association. J Clin Lipidol. 2026;20:708–737

4. Tang WHW, Bui QM, Cirino AL, Dellefave-Castillo L, Floyd BJ, Guerchicoff A, et al. Cardiologists’ perceptions of cardiogenetic testing and management. JACC Adv. 2025;4:101910

5. Jones LK, Chen N, Hassen DA, Betts MN, Klinger T, Hartzel DN, et al. Impact of a population genomic screening program on health behaviors related to familial hypercholesterolemia risk reduction. Circ Genom Precis Med. 2022;15:e003549

6. Murray B, Tichnell C, Burch AE, Calkins H, James CA. Strength of the genetic counselor: Patient relationship is associated with extent of increased empowerment in patients with arrhythmogenic cardiomyopathy. J Genet Couns. 2022;31:388–397

7. Ahmad F, McNally EM, Ackerman MJ, Baty LC, Day SM, Kullo IJ, et al. Establishment of specialized clinical cardiovascular genetics programs: Recognizing the need and meeting standards: A scientific statement from the american heart association. Circ Genom Precis Med. 2019;12:e000054

8. Greenberg SE, Boothe E, Delaney CL, Noss R, Cohen SA. Genetic counseling service delivery models in the united states: Assessment of changes in use from 2010 to 2017. J Genet Couns. 2020;29:1126–1141

9. Counselors NSoG. Professional status survey 2020: Service delivery and access. 2020

10. Brandt J, Quaid KA, Folstein SE, Garber P, Maestri NE, Abbott MH, et al. Presymptomatic diagnosis of delayed-onset disease with linked DNA markers. The experience in huntington’s disease. JAMA. 1989;261:3108–3114

11. Kater-Kuipers A, de Beaufort ID, Galjaard RH, Bunnik EM. Rethinking counselling in prenatal screening: An ethical analysis of informed consent in the context of non-invasive prenatal testing (nipt). Bioethics. 2020;34:671–678

12. Pacyna JE, Radecki Breitkopf C, Jenkins SM, Sutton EJ, Horrow C, Kullo IJ, et al. Should pretest genetic counselling be required for patients pursuing genomic sequencing? Results from a survey of participants in a large genomic implementation study. J Med Genet. 2019;56:317–324

13. Sutton EJ, Kullo IJ, Sharp RR. Making pretest genomic counseling optional: Lessons from the rave study. Genet Med. 2018;20:1157–1158

14. Green MJ, Biesecker BB, McInerney AM, Mauger D, Fost N. An interactive computer program can effectively educate patients about genetic testing for breast cancer susceptibility. Am J Med Genet. 2001;103:16–23

15. Quinn VF, Meiser B, Kirk J, Tucker KM, Watts KJ, Rahman B, et al. Streamlined genetic education is effective in preparing women newly diagnosed with breast cancer for decision making about treatment-focused genetic testing: A randomized controlled noninferiority trial. Genet Med. 2017;19:448–456

16. Rivers BJ MB, Applegate C, Tichnell C, Gordon C, McClellan R, Brown EE, Nunez K, Barth AS, Overby Taylor C, Yanek LR, James CA. Is it time for a paradigm shift? Tailored online video education instead of pretest genetic counseling facilitates high genetic test uptake and informed choice for adults seeking cardiovascular genetic testing. medRxiv. 2026

17. Frieser MJ, Wilson S, Vrieze S. Behavioral impact of return of genetic test results for complex disease: Systematic review and meta-analysis. Health Psychol. 2018;37:1134–1144

18. Wain KE, Azzariti DR, Goldstein JL, Johnson AK, Krautscheid P, Lepore B, et al. Variant interpretation is a component of clinical practice among genetic counselors in multiple specialties. Genet Med. 2020;22:785–792

19. Kullo IJ, Olson J, Fan X, Jose M, Safarova M, Radecki Breitkopf C, et al. The return of actionable variants empirical (rave) study, a mayo clinic genomic medicine implementation study: Design and initial results. Mayo Clin Proc. 2018;93:1600–1610

20. Schmidlen T, Schwartz M, DiLoreto K, Kirchner HL, Sturm AC. Patient assessment of chatbots for the scalable delivery of genetic counseling. J Genet Couns. 2019;28:1166–1177

21. Sweet K, Sturm AC, Schmidlen T, McElroy J, Scheinfeldt L, Manickam K, et al. Outcomes of a randomized controlled trial of genomic counseling for patients receiving personalized and actionable complex disease reports. J Genet Couns. 2017;26:980–998

22. Solomon IB, Boyd P, Xiao Y, Dang KR, Mochizuki A, Currey M, et al. A scalable new model of germline cancer genomic care delivery: Assessing psychological outcomes. Genet Med. 2026;28:102537

23. Swisher EM, Rayes N, Bowen D, Peterson CB, Norquist BM, Coffin T, et al. Remotely delivered cancer genetic testing in the making genetic testing accessible (magenta) trial: A randomized clinical trial. JAMA Oncol. 2023;9:1547–1555

24. Murray B, Gordon C, Christian S, Dzwiniel T, Tichnell C, Brown E, et al. Cardiovascular genetic counseling is associated with improved patient-reported outcomes across clinical indications and settings. Circ Genom Precis Med. 2026;19:e005514

25. Athens BA, Caldwell SL, Umstead KL, Connors PD, Brenna E, Biesecker BB. A systematic review of randomized controlled trials to assess outcomes of genetic counseling. J Genet Couns. 2017;26:902–933

26. Veach PM, Bartels DM, Leroy BS. Coming full circle: A reciprocal-engagement model of genetic counseling practice. J Genet Couns. 2007;16:713–728

27. Zierhut HA, Shannon KM, Cragun DL, Cohen SA. Elucidating genetic counseling outcomes from the perspective of genetic counselors. J Genet Couns. 2016;25:993–1001

28. Redlinger-Grosse K, Veach PM, Cohen S, LeRoy BS, MacFarlane IM, Zierhut H. Defining our clinical practice: The identification of genetic counseling outcomes utilizing the reciprocal engagement model. J Genet Couns. 2016;25:239–257

29. Ison HE, Ware SM, Schwantes-An TH, Freeze S, Elmore L, Spoonamore KG. The impact of cardiovascular genetic counseling on patient empowerment. J Genet Couns. 2019;28:570–577

30. McAllister M, Wood AM, Dunn G, Shiloh S, Todd C. The genetic counseling outcome scale: A new patient-reported outcome measure for clinical genetics services. Clin Genet. 2011;79:413–424

31. Bjelland I, Dahl AA, Haug TT, Neckelmann D. The validity of the hospital anxiety and depression scale. An updated literature review. J Psychosom Res. 2002;52:69–77

32. Hibbard JH, Stockard J, Mahoney ER, Tusler M. Development of the patient activation measure (pam): Conceptualizing and measuring activation in patients and consumers. Health Serv Res. 2004;39:1005–1026

33. Zakas AL, Leifeste C, Dudley B, Karloski E, Afonso S, Grubs RE, et al. The impact of genetic counseling on patient engagement in a specialty cancer clinic. J Genet Couns. 2019;28:974–981

34. Eifert GH, Thompson RN, Zvolensky MJ, Edwards K, Frazer NL, Haddad JW, et al. The cardiac anxiety questionnaire: Development and preliminary validity. Behav Res Ther. 2000;38:1039–1053

35. James CA, Tichnell C, Murray B, Daly A, Sears SF, Calkins H. General and disease-specific psychosocial adjustment in patients with arrhythmogenic right ventricular dysplasia/cardiomyopathy with implantable cardioverter defibrillators: A large cohort study. Circ Cardiovasc Genet. 2012;5:18–24

36. Brehaut JC, O’Connor AM, Wood TJ, Hack TF, Siminoff L, Gordon E, et al. Validation of a decision regret scale. Med Decis Making. 2003;23:281–292

37. Li M, Bennette CS, Amendola LM, Ragan Hart M, Heagerty P, Comstock B, et al. The feelings about genomic testing results (factor) questionnaire: Development and preliminary validation. J Genet Couns. 2019;28:477–490

38. DeMarco TA, Peshkin BN, Mars BD, Tercyak KP. Patient satisfaction with cancer genetic counseling: A psychometric analysis of the genetic counseling satisfaction scale. J Genet Couns. 2004;13:293–304

39. Glanton E, Cragun D, Zierhut H. Providing space in genetic counseling: Reflexive thematic analysis of long and short sessions across clinical specialties. J Genet Couns. 2026;35:e70232

40. Bui QM, Morales A, Adler ED, Urey MA, Sinha A, Wang J, et al. Real-world genetic testing practices in cardiomyopathy: National insights from 1.7 million patients. J Card Fail. 2026

41. Morales A, Moretz C, Ren S, Smith E, Callis TE, Hall T, et al. Real-world genetic testing utilization among patients with cardiomyopathy. Circ Genom Precis Med. 2024;17:e004028

42. Park J, Levin MG, Haggerty CM, Hartzel DN, Judy R, Kember RL, et al. A genome-first approach to aggregating rare genetic variants in lmna for association with electronic health record phenotypes. Genet Med. 2020;22:102–111

43. Nguyen MH, Applegate CD, Murray B, Zirikly A, Tichnell C, Gordon C, et al. Assessing genetic counseling efficiency with natural language processing. J Am Med Inform Assoc. 2026;33:295–303

